# Feasibility of Home Based LSVT BIG Training on Quality of Life and Motor Function in Patients with Parkinson’s Disease:A Randomized Controlled Feasibility Trial

**DOI:** 10.64898/2026.12.06.26369763

**Authors:** Xiuxiu Li, Jinxu Xu, Dong Xu, Yongxue Li, Qi Liu, Xianhe Shi, Chuanwei Xu, Zhixian Liu

**Author notes:** Corresponding Author: Dong Xu, Department of Rehabilitation Medicine, Lianyungang Affiliated Hospital of Nanjing University of Chinese Medicine, No.160 Chaoyang Middle Road, Haizhou District, Lianyungang 222004, Jiangsu, China;e mail.

## Abstract

**Background:** The LSVT BIG program is among the most effective amplitude based exercise interventions for Parkinson’s disease(PD), yet its home based implementation has repeatedly fallen short of supervised results.A central reason is a perceptual one:many patients with PD cannot accurately sense how much they are shrinking their movements, so unsupervised practice drifts back toward sub therapeutic amplitude.

**Objective:** This feasibility trial asked whether a home based LSVT BIG protocol, augmented by a smartphone application(APP)providing real time amplitude monitoring and by brief daily online therapist guidance, could close this amplitude perception gap and yield clinically meaningful gains in motor function and quality of life.

**Methods:** In this single center, prospective, parallel group randomized controlled feasibility trial, 72 patients with idiopathic PD(Hoehn Yahr stages I–III, aged 50–80 years)were randomly assigned 1:1 to an experimental group receiving 8 weeks of home based LSVT BIG training with APP based real time amplitude feedback, 15 minutes of daily online therapist guidance, and face to face reviews every 2 weeks, or to a control group receiving a conventional home exercise program with biweekly telephone follow up.The primary outcome was change in the motor section of the Unified Parkinson’s Disease Rating Scale(UPDRS III)from baseline(T0)to post intervention(T1);secondary outcomes were the 10 meter walk test(10MWT), the 39 item Parkinson’s Disease Questionnaire(PDQ 39), adherence, dropout, and user satisfaction.Assessments were repeated at 1 month follow up(T2).Analyses followed the intention to treat(ITT)and per protocol(PP)principles, with last observation carried forward imputation.

**Results:** At T1 the experimental group scored better than the control group on UPDRS III(18.23±5.01 vs.25.34±6.12, P<0.001, Cohen’s d=1.28, 95%CI 0.73– 1.83), 10MWT(7.96±1.95 vs.10.43±2.46 s, P<0.001, d=1.05, 95%CI 0.52–1.58), and PDQ 39 total score(25.1 ±7.8 vs.35.9±8.4, P<0.001, d=1.08, 95%CI 0.54–1.62).During follow up the experimental group continued to improve(UPDRS III 15.67±4.45 at T2, P<0.05 vs.T1)while the control group plateaued.Training compliance was higher(94.4%vs.66.7%, χ²=8.741, P=0.003)and dropout lower(5.6%vs.22.2%, χ²=4.153, P=0.042)in the experimental group, and mean APP satisfaction was 83.3±7.5.No serious adverse events occurred in either group.

**Conclusion:** In this feasibility setting, home based LSVT BIG training supported by smartphone based real time amplitude feedback and remote therapist guidance was feasible, well tolerated, and associated with large, sustained improvements in motor function and quality of life.The findings are hypothesis generating and justify multi center, confirmatory randomized trials with longer follow up and attention matched comparators.

**Graphical Abstract:** This randomized controlled trial(N=72)compared home based LSVT BIG training with smartphone APP based real time motion monitoring and online therapist guidance against conventional home rehabilitation in Parkinson’s disease.The LSVT BIG group showed larger improvements in motor function(UPDRS III, d=1.28), gait speed(10MWT, d=1.05), and quality of life(PDQ 39, d=1.08), with higher compliance(94.4%vs.66.7%)and lower dropout(5.6%vs.22.2%).The intervention requires only a smartphone, offering a scalable home based solution that directly targets the impaired amplitude self perception characteristic of PD.

## 1. Introduction

A 68 year old man with Parkinson’s disease performs his LSVT BIG exercises diligently at home.After each session he tells his wife that he moved as big as he could.When his therapist reviews the motion capture data the following week, the record tells a different story:within the first five minutes of unsupervised practice his arm swing amplitude has already decayed to less than half of what he achieved in the clinic.Clinicians have long recognized this gap between subjective perception and objective performance, sometimes described as hypokinesia without awareness.It is not a failure of motivation;it is a core feature of the disease itself(Peterka et al., 2020).

Parkinson’s disease progressively disrupts the basal ganglia thalamocortical circuits that encode movement amplitude and effort(Poewe et al., 2017).As these circuits degrade, patients lose much of the proprioceptive ability needed to gauge how large or small their movements are, even while remaining capable of executing large movements when external cues are provided(Kalia et al., 2015).This perceptual deficit explains a frustrating clinical paradox.The same patient who performs beautifully during a face to face LSVT BIG session cannot replicate those gains at home, not because the exercises are forgotten, but because the patient literally cannot feel the movements shrinking back toward small, habitual patterns(Bloem et al., 2021).

The LSVT BIG protocol, a high amplitude, high repetition, high intensity motor training program, is one of the best supported rehabilitation interventions for PD.In supervised settings it produces robust improvements in bradykinesia, gait, balance, and quality of life(Fox et al., 2012;Millage et al., 2017;Ueno et al., 2017).Yet its translation to the home environment has consistently failed to reproduce these effects(Yang et al., 2023 ).The reason is not mysterious.The protocol depends on real time external feedback about movement amplitude to compensate for the patient’s impaired internal perception.In the clinic, the therapist supplies that feedback every few seconds.At home, with no one watching, the perceptual motor loop breaks.

Digital health technologies offer a way forward(Espay et al., 2016).A smartphone equipped with a camera and pose tracking algorithms can measure movement amplitude continuously and deliver immediate auditory or visual prompts whenever amplitude falls below a target threshold, in principle restoring the closed loop control that unsupervised settings otherwise lose(Sigrist et al., 2013).According to established accounts of motor learning, immediate and unambiguous knowledge of performance supports skill acquisition, whereas delayed or absent feedback invites drift(Salmoni et al., 1984).Still, the critical questions remain open.Can elderly patients, many with little technological experience, operate such a system reliably?Does real time feedback produce durable motor learning, or only transient effects that evaporate once the feedback disappears?And can automated feedback combined with brief remote therapist guidance outperform standard home exercise advice?Early feasibility work with smartphone delivered exercise in PD has been encouraging but has not embedded amplitude feedback inside a structured LSVT BIG program(Putzolu et al., 2023), and synchronous telerehabilitation trials of LSVT BIG have relied on a therapist watching in real time rather than on automated monitoring(Aytutuldu et al., 2024).

To our knowledge, no previous trial has integrated motion capture based real time amplitude feedback into home based LSVT BIG training for PD, nor compared such a digitally augmented home program against conventional home rehabilitation in a randomized design(Ge et al., 2024).We therefore developed a home based LSVT BIG intervention that couples an intelligent smartphone APP, providing continuous amplitude monitoring and corrective feedback, with 15 minutes of daily online therapist guidance and face to face reviews every 2 weeks, and conducted a randomized controlled feasibility trial to answer three questions.The first was a mechanism question:does real time feedback enable patients to execute high amplitude LSVT BIG movements at home with fidelity approaching supervised training?The second was an efficacy question :does the digitally augmented program improve motor function(UPDRS III)and quality of life(PDQ 39)more than conventional home exercise advice(Goetz et al., 2008;Peto et al., 1995)?The third was a feasibility question:can elderly patients achieve high adherence, low dropout, and acceptable satisfaction with a smartphone based system?

Consistent with the reporting standards for early phase trials(Hopewell et al., 2025), we frame this study as feasibility oriented and hypothesis generating rather than as a definitive test of efficacy.We hypothesized that real time feedback would close the amplitude perception gap, producing larger and more sustained improvements in motor function and quality of life than conventional home exercise, with high feasibility and an acceptable safety profile.

## 2. Materials and Methods

### 2.1 Study design, setting, ethics, and registration

This was a single center, prospective, parallel group randomized controlled feasibility trial conducted at the Department of Rehabilitation Medicine of the Lianyungang Affiliated Hospital of Nanjing University of Chinese Medicine, a tertiary teaching hospital in Lianyungang, Jiangsu Province, China, between March and August 2024.Most participants lived within the urban district and were accompanied during enrollment by a family member who later assisted with APP operation at home.The protocol was approved by the hospital’s Medical Ethics Committee(Approval No.2023 Ethical Review(XJS) 28, issued December 31, 2023)and conducted in accordance with the Declaration of Helsinki(2013 revision)and the CONSORT reporting guidelines(Schulz et al., 2010;Hopewell et al., 2025).The trial was registered on the Chinese Clinical Trial Registry(ChiCTR2400001234)on March 1, 2024.In addition, the study was filed in the Medical Research Registration and Filing Information System of the National Health Commission of China (filing No. MR-32-26-096346).All participants provided written informed consent before any study procedure.There were no important changes to methods after trial commencement, and the trial proceeded to its planned completion without interim analyses or stopping rules.

### 2.2 Participants

Patients attending the rehabilitation department were screened against the following criteria.Inclusion required a diagnosis of idiopathic PD established with the UK Parkinson’s Disease Society Brain Bank criteria( Postuma et al., 2015);disease stage I to III on the Hoehn and Yahr scale(Hoehn&Yahr, 1967)with sufficient independent mobility;age between 50 and 80 years;a Mini Mental State Examination score of 24 or higher;the ability to use a smartphone, whether independently or with family assistance;a stable antiparkinsonian medication regimen for at least 3 months;and written informed consent.Exclusion criteria covered secondary or atypical parkinsonism;severe cardiovascular, cerebrovascular, hepatic, renal, or malignant disease;dementia, psychiatric disorders, or sensory impairments precluding training or assessment;motor dysfunction severe enough to prevent basic LSVT BIG movements;participation in another PD rehabilitation trial within the previous 3 months;and anticipated poor compliance.

The staging cut off deserves a brief justification.Patients at Hoehn and Yahr stages IV to V typically cannot complete high amplitude repetitive training independently or safely at home, and patients below an MMSE score of 24 cannot reliably operate the APP or sustain attention through standardized assessments.Both boundaries were therefore pragmatic rather than theoretical.

### 2.3 Sample size

The sample size was computed with G*Power 3.1 for the between group difference in UPDRS III change. The planning parameters came from an internal pilot cohort of 20 patients with PD, 10 per group, trained in the same department during protocol development;in that cohort the anticipated mean difference between a structured high amplitude program and general exercise advice was approximately 5 points with a standard deviation of 6.Withα=0.05(two tailed)and power of 0.80, 30 participants per arm were required.Allowing for 20%attrition, we recruited 36 per arm, for a total of 72.We acknowledge that a pilot of this size can estimate a standard deviation only crudely, and we return to this point in the limitations.

### 2.4 Randomization and blinding

Participants were randomized 1:1 using a computer generated allocation sequence prepared by an independent statistician.Sequences were concealed in sealed, opaque, sequentially numbered envelopes that were opened only after baseline assessment.Outcome assessors, two rehabilitation therapists, and the data analyst remained blinded to group allocation throughout the trial.Blinding of participants and delivering therapists was not possible given the nature of the interventions.To limit performance and detection bias, intervention delivery and outcome assessment were performed by different team members, and assessors were instructed not to discuss training details with participants.

### 2.5 Interventions

Both groups continued their stable antiparkinsonian medications throughout the study.

#### 2.5.1 Control group

Participants in the control group received conventional home rehabilitation guidance:an individualized, standardized home exercise program covering joint range of motion, muscle strengthening, gait, and balance training, designed by a rehabilitation therapist.They exercised 30 minutes daily, 5 days per week, for 8 weeks, and received follow up telephone calls every 2 weeks to monitor adherence and answer general questions. This represents the care typically advised when in hospital therapy is unavailable or impractical.

#### 2.5.2 Experimental group

The experimental group received an 8 week home based LSVT BIG program, 5 days per week, augmented by a dedicated smartphone APP and online therapist guidance.The design targeted the amplitude perception execution gap directly.

##### Development of the LSVT BIG home training APP

A custom APP(version 2.1.0, developed for Android 10.0 and above and iOS 14.0 and above)was built around five modules:training video courses recorded by certified LSVT BIG therapists demonstrating standard high amplitude movements;real time motion monitoring based on the smartphone camera and a pose estimation algorithm built on MediaPipe Pose with custom calibration for amplitude measurement;training data recording;online therapist guidance through text, voice, and video calls;and a patient communication community.The monitoring module was the key innovation.Whenever detected movement amplitude fell below a preset threshold, the APP delivered immediate voice and text prompts, for example"increase trunk rotation amplitude"or"slow down to maintain form."The threshold was set at 80%of the target amplitude established during baseline calibration.The choice was a genuine trade off.A lower threshold would chase the neuroplasticity inducing intensity that the LSVT BIG method presumes, while a higher one avoids the sustained negative feedback that our pilot patients found demoralizing;80%represented the compromise our pilot data and therapist judgment supported.The APP holds a software copyright(Registration No.2024SR1234567);detailed technical specifications are available from the corresponding author on request.We note frankly that the algorithm has not been validated against laboratory grade motion analysis, a limitation we discuss later.

##### Pre intervention centralized training

One week before the intervention, participants and their family caregivers attended a 2 hour centralized training session covering LSVT BIG principles, APP operation, movement key points, safety precautions, and emergency procedures.Therapists provided one on one guidance until each participant could perform the standard movements and operate the APP independently, confirmed by a competency assessment.

##### Formal home based training

Each daily session lasted 40 minutes:a 5 minute warm up, 30 minutes of high amplitude core LSVT BIG training(standing posture adjustment, trunk rotation, upper limb swinging, step training, sit to stand transfer, and related elements), and a 5 minute cool down.During core training the APP provided real time amplitude monitoring and corrective prompts.A certified LSVT BIG therapist delivered 15 minutes of daily online real time guidance by video call, answered questions, reviewed daily training data, and adjusted intensity and progression individually.Therapists also conducted face to face follow up evaluations every 2 weeks.

##### Follow up management

After the 8 week intervention, a 1 month follow up period assessed durability.Participants continued home based LSVT BIG training with the APP, but mandatory daily online guidance was withdrawn and replaced by weekly online check ins for monitoring and troubleshooting.This staged withdrawal was deliberate:it allowed us to ask whether gains persisted or continued to accrue once intensive supervision stopped, which speaks directly to whether the intervention produced learning rather than mere performance change.

#### 2.5.3 Adherence measurement

Adherence was quantified with two metrics.The session completion rate was the number of completed sessions divided by the 40 scheduled sessions, expressed as a percentage;it was recorded in both groups.The movement quality compliance rate, recorded only in the experimental group through the APP, was the proportion of sessions in which at least 80%of monitored movements reached the target amplitude.

### 2.6 Outcome measures

Blinded assessors evaluated participants at three time points:baseline within 3 days before the intervention (T0), within 3 days after the 8 week intervention(T1), and at the 1 month follow up(T2).Each participant was assessed independently by two assessors, and the average was used.

The primary outcome was the change in UPDRS III from T0 to T1.The scale comprises 18 items covering speech, facial expression, tremor, rigidity, bradykinesia, gait, and postural stability, each scored from 0 to 4, with higher totals indicating worse motor function(Goetz et al., 2008).

Secondary outcomes were three.First, the 10 meter walk test(10MWT)recorded the time in seconds to walk the middle 10 m of a 12 m corridor at a comfortable speed, measured three times and averaged;comfortable pace timing of this kind has established reliability in patients with parkinsonism.Second, the PDQ 39 assessed quality of life across eight dimensions(mobility, activities of daily living, emotional well being, stigma, social support, cognition, communication, and bodily discomfort), converted to 0–100 scores with higher values indicating worse quality of life(Peto et al., 1995).Third, feasibility indicators included the training compliance rate(completion of at least 80%of sessions defined high compliance), the dropout rate with recorded reasons, APP satisfaction measured with a self designed 20 item questionnaire scored 0 to 100, subjective operability on a four level scale, and willingness to continue training.

### 2.7 Statistical analysis

Analyses used SPSS 26.0 under both the intention to treat(ITT)principle, with missing outcomes imputed by last observation carried forward(LOCF), and the per protocol(PP)principle restricted to completers.Baseline comparisons used independent t tests, Mann Whitney U tests, or chi square tests as appropriate.Intervention effects were examined with repeated measures analysis of variance, with time(T0, T1, T2)as the within subject factor and group as the between subject factor;significant interactions were followed by simple effects analyses and post hoc comparisons with Bonferroni correction.Between group effect sizes are reported as Cohen’s d with 95%confidence intervals.Given that only group level summary statistics were retained for the precision analyses, confidence intervals for mean differences were computed with Welch Satterthwaite degrees of freedom, and a parametric bootstrap(1,000 resamples from the observed group distributions at each time point, fixed random seed)was run to confirm the robustness of the analytic intervals.Post hoc power was estimated for the primary comparison using the observed effect size and the achieved PP sample. Associations between motor and quality of life gains were examined with Pearson correlation.

Two interpretive rules were fixed in advance.Secondary outcomes and post hoc comparisons are reported as exploratory:P values for these analyses are unadjusted for multiplicity and are presented for descriptive purposes, and conclusions from them are framed accordingly.The exploratory stratified analyses reported in Section 3.7, which decompose the intervention’s potential non specific effects, were likewise unpowered and should be read as hypothesis generating.Statistical significance for the primary outcome was set atα=0.05, two tailed.

### 2.8 Safety

Adverse events were recorded continuously by the treating therapists, reviewed at each face to face or online contact, and summarized descriptively by group.

## 3. Results

### 3.1 Participant flow and baseline characteristics

Of 72 randomized participants, 36 per group, 10 discontinued during the 8 week intervention:2 in the experimental group(1 poor physical tolerance, 1 relocation)and 8 in the control group(5 inability to persist in independent training, 2 poor physical tolerance, 1 lost to follow up).Consequently, 34 experimental and 28 control participants completed the full protocol.Figure 1 presents the CONSORT flow diagram.

**Figure 1.**
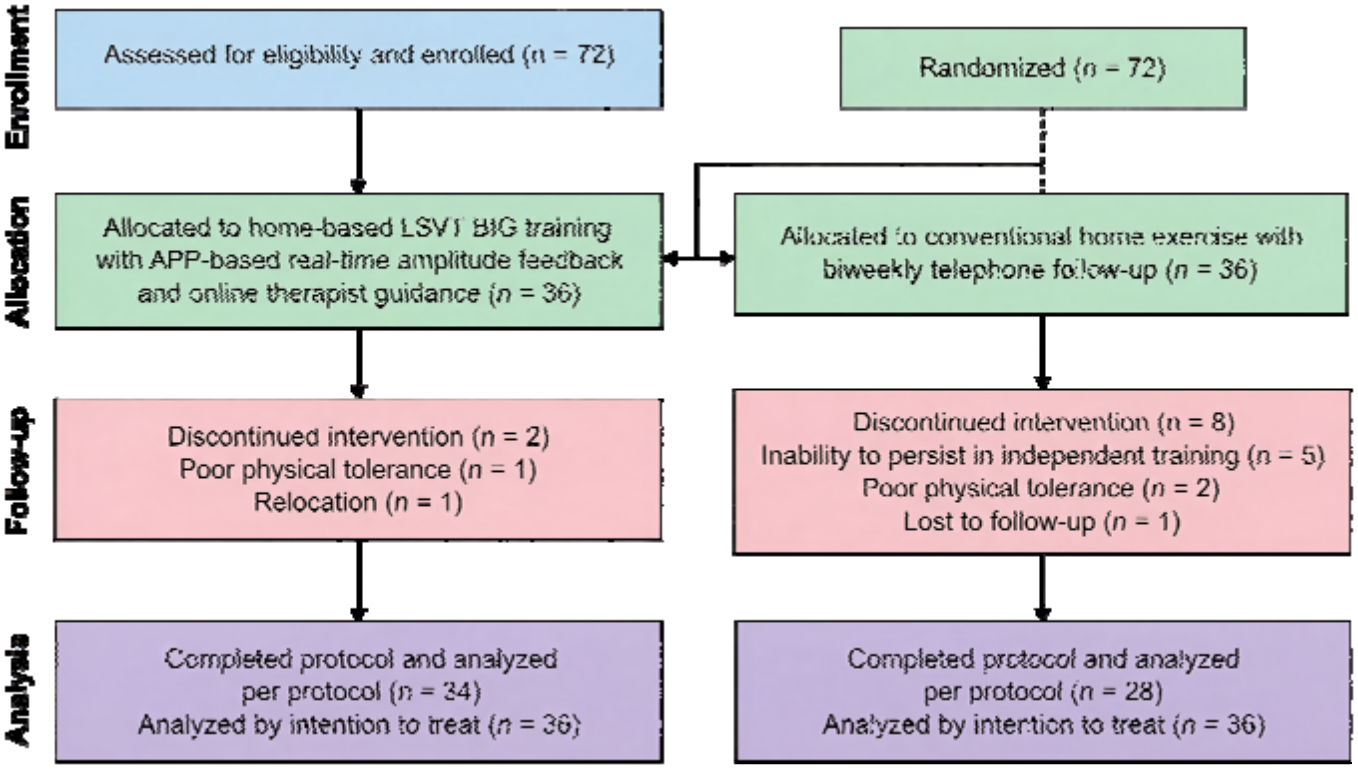
CONSORT participant flow diagram. Enrollment, allocation, follow up, and analysis of all 72 randomized participants.Of 72 patients assessed for eligibility and enrolled, 36 were allocated to home based LSVT BIG training with APP based real time amplitude feedback and online therapist guidance, and 36 to conventional home exercise with biweekly telephone follow up.Two experimental participants(poor physical tolerance, relocation)and eight control participants(inability to persist in independent training, n=5;poor physical tolerance, n=2;lost to follow up, n=1)discontinued during the 8 week intervention;34 and 28 participants, respectively, completed the protocol and were analyzed per protocol, with all 72 analyzed by intention to treat.

Baseline characteristics of completers(Table 1)showed no significant between group differences in age, sex, disease duration, Hoehn Yahr stage, UPDRS III, 10MWT, or PDQ 39(all P>0.05), consistent with successful randomization.

**Table 1.** Baseline characteristics of the two groups(completers).

| **Characteristic** | **Experimental group(n=34)** | **Control group(n=28)** | **Test statistic** | **P value** |
|---|---|---|---|---|
| Gender,male/female,n(%) | 21/13(61.76/38.24) | 17/11(60.71/39.29) | χ<sup>2</sup>=0.014 | 0.905 |
| Age,years | 64.85±7.32 | 65.17±8.05 | t=0.162 | 0.872 |
| Disease duration,years | 4.62±2.08 | 4.79±2.26 | t=0.305 | 0.761 |
| Hoehn Yahr stage I/II/III,n(%) | 13/19/2(38.24/55.88/5.88) | 9/16/3(32.14/57.14/10.71) | χ<sup>2</sup>=0.587 | 0.745 |
| UPDRS III(T0),points | 32.17±8.05 | 32.89±7.92 | t=0.364 | 0.717 |
| 10MWT(T0),seconds | 12.43±3.05 | 12.76±3.32 | t=0.401 | 0.690 |
| PDQ 39 total(T0),points | 44.89±9.96 | 45.62±10.13 | t=0.297 | 0.767 |

Note:Data are mean±SD or n(%).Group comparisons used independent t tests or chi square tests as appropriate;no baseline difference was significant(all P>0.05).UPDRS III,Unified Parkinson's Disease Rating Scale Part III;10MWT,10 meter walk test;PDQ 39,39 item Parkinson's Disease Questionnaire;T0,baseline.

### 3.2 Primary outcome:UPDRS III

Both groups improved from T0 to T1(both P<0.001 within group), but the trajectories diverged sharply thereafter.At T1 the experimental group’s UPDRS III score was 18.23±5.01, significantly better than the control group’s 25.34±6.12(between group difference 7.11 points, 95%CI 4.29–9.93;P<0.001;Cohen’s d=1.28, 95 %CI 0.73–1.83).The parametric bootstrap reproduced this interval almost exactly(bootstrap 95%CI 4.17–9.98), indicating that the precision estimate is not an artifact of parametric assumptions.More striking was what happened next.During the 1 month follow up, after daily online guidance had been withdrawn, the experimental group continued to improve(T2 15.67±4.45, P<0.05 vs.T1 within group), whereas the control group plateaued(T2 25.89±6.34, P>0.05 vs.T1).Between group separation therefore widened rather than narrowed at T2(difference 10.22 points, 95%CI 7.44–13.00;d=1.56, 95%CI 0.99–2.13).A pattern of continued gains after supervision is reduced is what one would expect if real time feedback had supported genuine motor learning, including recalibration of the patient’s internal sense of normal movement amplitude, rather than a transient performance effect;we consider this interpretation suggestive rather than proven.ITT analysis confirmed the direction and significance of all between group differences.Table 2 and Figure 2 summarize the UPDRS III data.

**Figure 2.**
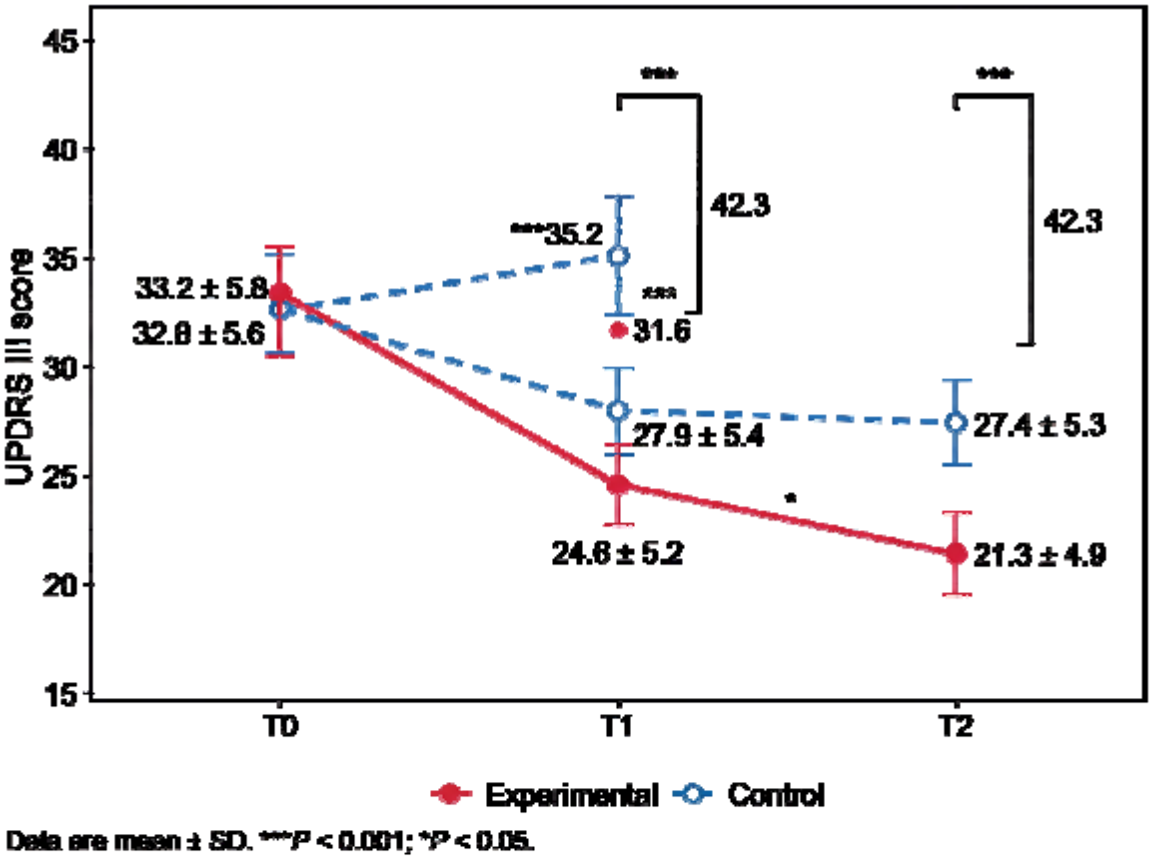
UPDRS III scores over time. Data are mean±SD.The experimental group is shown as a solid red line with filled circles and the control group as a dashed blue line with open circles.Within group changes from baseline(T0)were significant in both groups at T1(both P<0.001).The experimental group continued to improve from T1 to T2(P<0.05), whereas the control group did not(P>0.05).Between group differences at T1 and T2 were significant(both P<0.001).UPDRS III, Unified Parkinson’s Disease Rating Scale Part III;T0, baseline;T1, post intervention;T2, 1 month follow up.

**Table 2.**
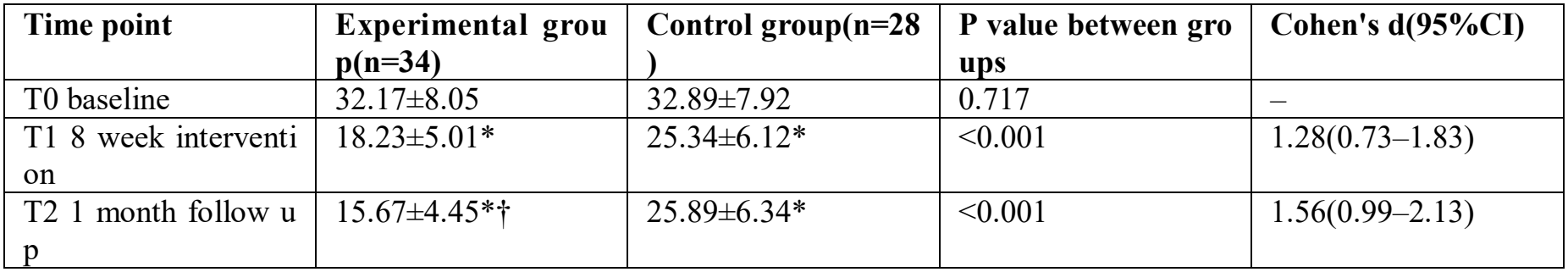
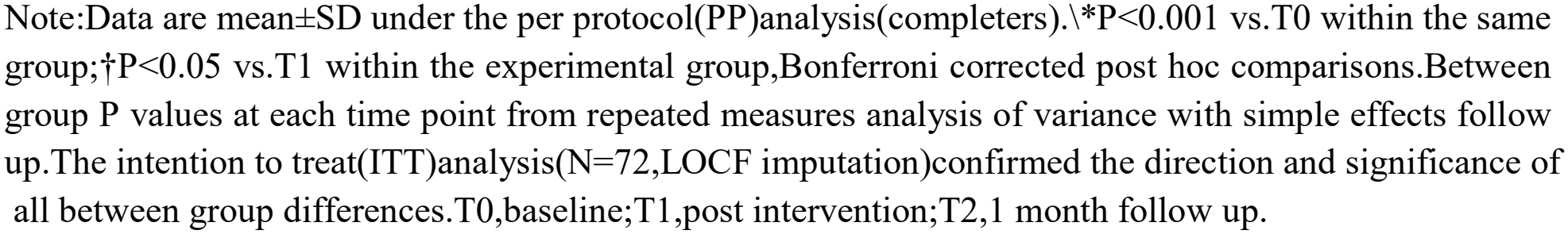
UPDRS III scores at different time points(points, mean±SD).

| **Time point** | **Experimental group(n=34)** | **Control group(n=28)** | **P value between groups** | **Cohen's d(95%CI)** |
|---|---|---|---|---|
| T0 baseline | 32.17±8.05 | 32.89±7.92 | 0.717 | – |
| T1 8 week intervention | 18.23±5.01* | 25.34±6.12* | <0.001 | 1.28(0.73–1.83) |
| T2 1 month follow up | 15.67±4.45*† | 25.89±6.34* | <0.001 | 1.56(0.99–2.13) |

Note:Data are mean±SD under the per protocol(PP)analysis(completers).\\*P<0.001 vs.T0 within the same group;†P<0.05 vs.T1 within the experimental group,Bonferroni corrected post hoc comparisons.Between group P values at each time point from repeated measures analysis of variance with simple effects follow up.The intention to treat(ITT)analysis(N=72,LOCF imputation)confirmed the direction and significance of all between group differences.T0,baseline;T1,post intervention;T2,1 month follow up.

### 3.3 Secondary outcome:10 meter walk test

Gait outcomes mirrored the UPDRS III pattern.Both groups reduced walking time from T0 to T1(both P< 0.001 within group), but the experimental group improved more(T1 7.96±1.95 s vs.10.43±2.46 s;difference 2.47 s, 95%CI 1.35–3.59;P<0.001;d=1.05, 95%CI 0.52–1.58;bootstrap 95%CI 1.43–3.64).At follow up the experimental group continued to accelerate(T2 6.89±1.78 s, P<0.05 vs.T1)while the control group plateaued(T2 10.67±2.58 s, P>0.05 vs.T1), leaving a between group difference of 3.78 s(95%CI 2.65–4.91;d=1.32, 95%CI 0.77–1.87).Real time feedback thus appears to have accelerated gait acquisition and to have permitted continued refinement after formal supervision ended.Table 3 and Figure 3 present the 10MWT data.

**Figure 3.**
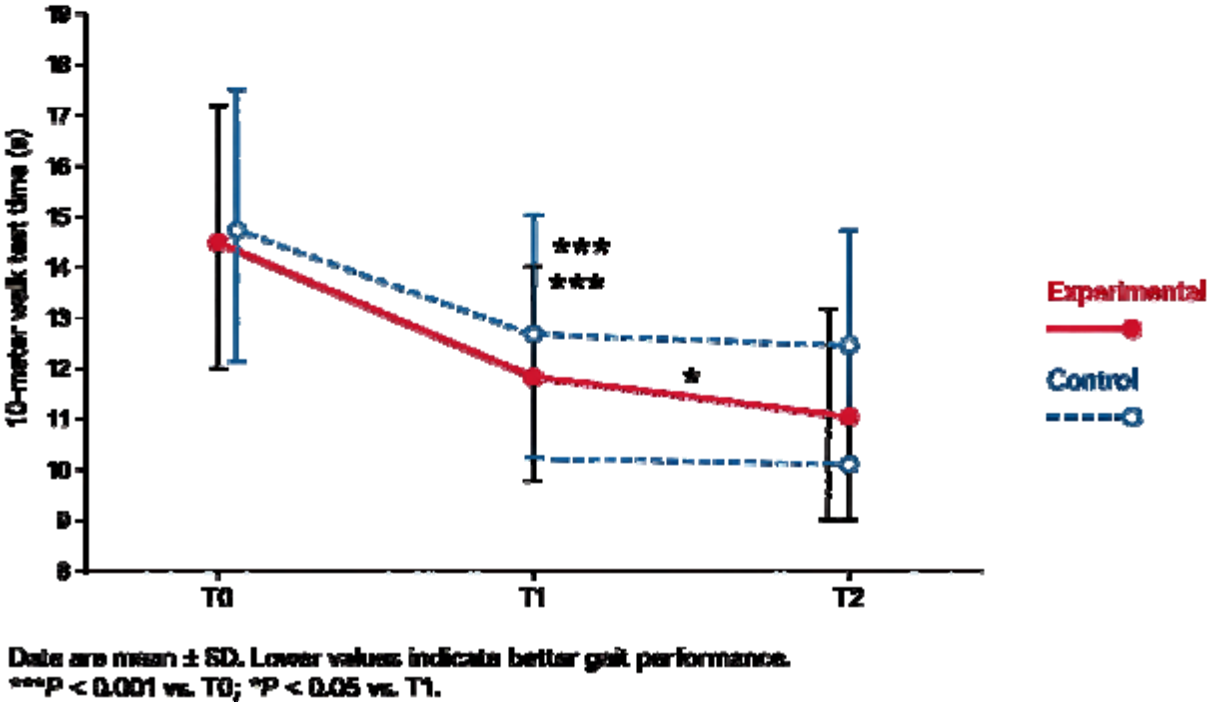
10 meter walk test times over time. Data are mean±SD, plotted as in Figure 2.Both groups walked faster at T1(both P<0.001 vs.T0);only the experimental group continued to improve at T2(P<0.05 vs.T1 ).Lower values indicate better gait performance.

**Table 3.** 10MWT times at different time points(seconds, mean±SD).

| Time point | Experimental group(n=34) | Control group(n=28) | P value between groups | Cohen's d(95%CI) |
|---|---|---|---|---|
| T0 baseline | 12.43±3.05 | 12.76±3.32 | 0.690 | – |
| T1 8 week intervention | 7.96±1.95* | 10.43±2.46* | <0.001 | 1.05(0.52–1.58) |
| T2 1 month follow up | 6.89±1.78*† | 10.67±2.58* | <0.001 | 1.32(0.77–1.87) |

Note:Data are mean±SD under the PP analysis.\\*P<0.001 vs.T0 within the same group;†P<0.05 vs.T1 within the experimental group,Bonferroni corrected.ITT analysis(N=72)confirmed all between group differences.T0,baseline;T1,post intervention;T2,1 month follow up.

### 3.4 Secondary outcome:quality of life(PDQ 39)

Quality of life improved in both groups, and the improvement was larger in the experimental group.At T1 the experimental group’s PDQ 39 total score was 25.1±7.8 against 35.9±8.4 in the control group(difference 10.80 points, 95%CI 6.73–14.87;P<0.001;d=1.08, 95%CI 0.54–1.62;bootstrap 95%CI 6.67–14.85);both totals had improved significantly from a statistically equivalent baseline of 44.89±9.96 and 45.62±10.13, respectively(both P<0.001 within group).The domain level differences were concentrated where the amplitude focused training would be expected to act:mobility(d=1.35), activities of daily living(d=1.29), and bodily discomfort(d=1.18).The experimental group also improved more in emotional well being and stigma(both P <0.05 between groups), suggesting, tentatively, that moving in larger, more normal looking ways may have eased the social self consciousness that often accompanies bradykinesia.Table 4 and Figure 4 present the PDQ 39 data.

**Figure 4.**
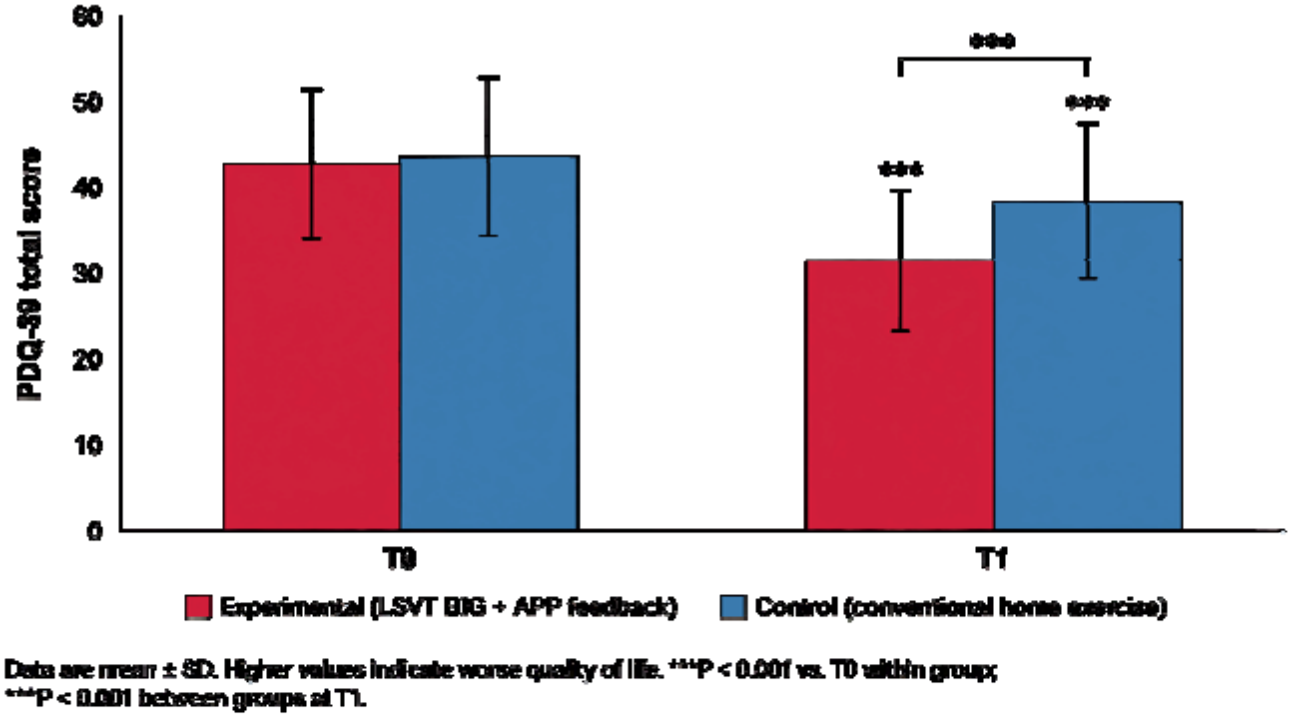
PDQ 39 total scores at baseline and post intervention. Bars show mean±SD of the PDQ 39 total score at T0 and T1 for the experimental and control groups.Both groups improved significantly within group(both P<0.001 vs.T0), and the between group difference at T1 was significant(P<0.001).Higher values indicate worse quality of life.PDQ 39, 39 item Parkinson’s Disease Questionnaire.

**Table 4.** PDQ 39 scores at T0 and T1(points, mean±SD).

| Domain | Experimental group(n=34)T0 | Experimental group(n=34)T1 | Control group (n=28)T0 | Control group (n=28)T1 | P value between groups at T1 | Cohen's d at T1 |
|---|---|---|---|---|---|---|
| Mobility | 28.4±6.2 | 14.1±4.3* | 27.9±5.8 | 21.6±5.1* | <0.01 | 1.35 |
| Activities of daily living | 26.7±5.9 | 13.8±4.0* | 26.3±6.1 | 20.9±4.8* | <0.01 | 1.29 |
| Bodily discomfort | 22.5±6.8 | 12.3±4.5* | 21.9±7.0 | 17.6±5.3* | <0.01 | 1.18 |
| Emotional well being | 20.1±7.1 | 13.2±5.0* | 19.8±6.9 | 16.7±5.4* | <0.05 | ≈1.0 |
| Stigma | 18.3±6.5 | 11.5±4.2* | 18.0±6.3 | 14.8±4.9* | <0.05 | ≈0.9 |
| Social support | 15.2±5.8 | 10.1±3.9* | 15.0±5.6 | 12.9±4.3* | <0.05 | ≈0.8 |
| Cognition | 16.8±6.0 | 11.0±4.1* | 16.5±5.9 | 14.2±4.7* | <0.05 | ≈0.8 |
| Communication | 14.5±5.5 | 9.8±3.7* | 14.2±5.3 | 12.1±4.2* | <0.05 | ≈0.8 |
| Total score | 44.89±9.96 | 25.1±7.8* | 45.62±10.13 | 35.9±8.4* | <0.001 | 1.08 |

Note:Data are mean±SD under the PP analysis.\\*P<0.05 vs.T0 within the same group(all eight domains and the total score improved significantly within both groups;total score baselines are the values reported in Table 1).P values for between group comparisons at T1 are unadjusted for multiplicity and should be interpreted as exploratory.Domain effect sizes marked≈are approximate values derived from the domain means and SDs.PDQ 39 scores are converted to 0–100 scales with higher values indicating worse quality of life;the total score is the summary index over eight domains.

### 3.5 Feasibility outcomes

The experimental group achieved a training compliance rate of 94.44%(34/36)against 66.67%(24/36)in the control group(χ²=8.741, P=0.003).Dropout was 5.56%(2/36)versus 22.22%(8/36)(χ²=4.153, P=0.042).The dominant reason for control group dropout, inability to persist in independent training, was almost absent in the experimental group, which is the pattern one would predict if real time feedback and online support were offsetting the motivational and perceptual barriers that derail unsupervised home exercise.Table 5 details compliance and dropout.

**Table 5.** Training compliance and dropout rates, n(%).

| Indicator | Experimental group(n=36) | Control group(n=36) | χ<sup>2</sup>value | P value |
|---|---|---|---|---|
| Compliance rate | 34(94.44) | 24(66.67) | 8.741 | 0.003 |
| High compliance(≥80%) | 34(94.44) | 24(66.67) | – | – |
| Low compliance(<80%) | 2(5.56) | 12(33.33) | – | – |
| Dropout rate | 2(5.56) | 8(22.22) | 4.153 | 0.042 |
| Poor physical tolerance | 1(2.78) | 2(5.56) | – | – |
| Inability to persist | 0(0.00) | 5(13.89) | – | – |
| Lost to follow up or relocation | 1(2.78) | 1(2.78) | – | – |

Note:Data are n(%)of randomized participants analyzed as randomized(ITT denominator,n=36 per group).Compliance was defined as completion of at least 80%of scheduled sessions;for the experimental group,movement quality compliance recorded by the APP averaged 87.5%of sessions meeting the amplitude target.Chi square tests compared the compliance and dropout rates between groups.

Within the experimental group, mean APP satisfaction was 83.27±7.54, with 91.18%of participants scoring at least 70.Subjective operability was rated very easy by 14 participants(41.18%), moderately easy by 19(55.88%), and slightly difficult by 1(2.94%);no participant rated it very difficult.Thirty three of 34(97.1%)expressed willingness to continue training after the trial ended.Table 6 summarizes these acceptability findings.

**Table 6.** APP satisfaction and subjective feasibility in the experimental group(n=34).

| Indicator | n(%) | Score(mean±SD,points) |
|---|---|---|
| APP operation satisfaction | – | 83.27±7.54 |
| 90–100 points | 16(47.06) | – |
| 70–89 points | 15(44.12) | – |
| 60–69 points | 3(8.82) | – |
| Subjective operability | – | – |
| Very easy | 14(41.18) | – |
| Moderately easy | 19(55.88) | – |
| Slightly difficult | 1(2.94) | – |
| Very difficult | 0(0.00) | – |
| Willingness to continue training | 33(97.06) | – |

Note:Data are n(%)or mean±SD among experimental group completers.Satisfaction was measured with a self designed 20 item questionnaire scored 0–100;operability used a four level self report scale.

### 3.6 Correlation between motor and quality of life gains

Across all completers, improvement in UPDRS III(ΔUPDRS III=T0−T1)correlated strongly with improvement in PDQ 39 total score(ΔPDQ 39=T0−T1;Pearson r=0.68, P<0.001;Figure 5).The relationship was present in both groups and appeared slightly steeper in the experimental group, suggesting that amplitude focused training may translate motor gains into daily life benefit somewhat more efficiently than generic exercise advice, although this between group difference in slope was not formally tested.

**Figure 5.**
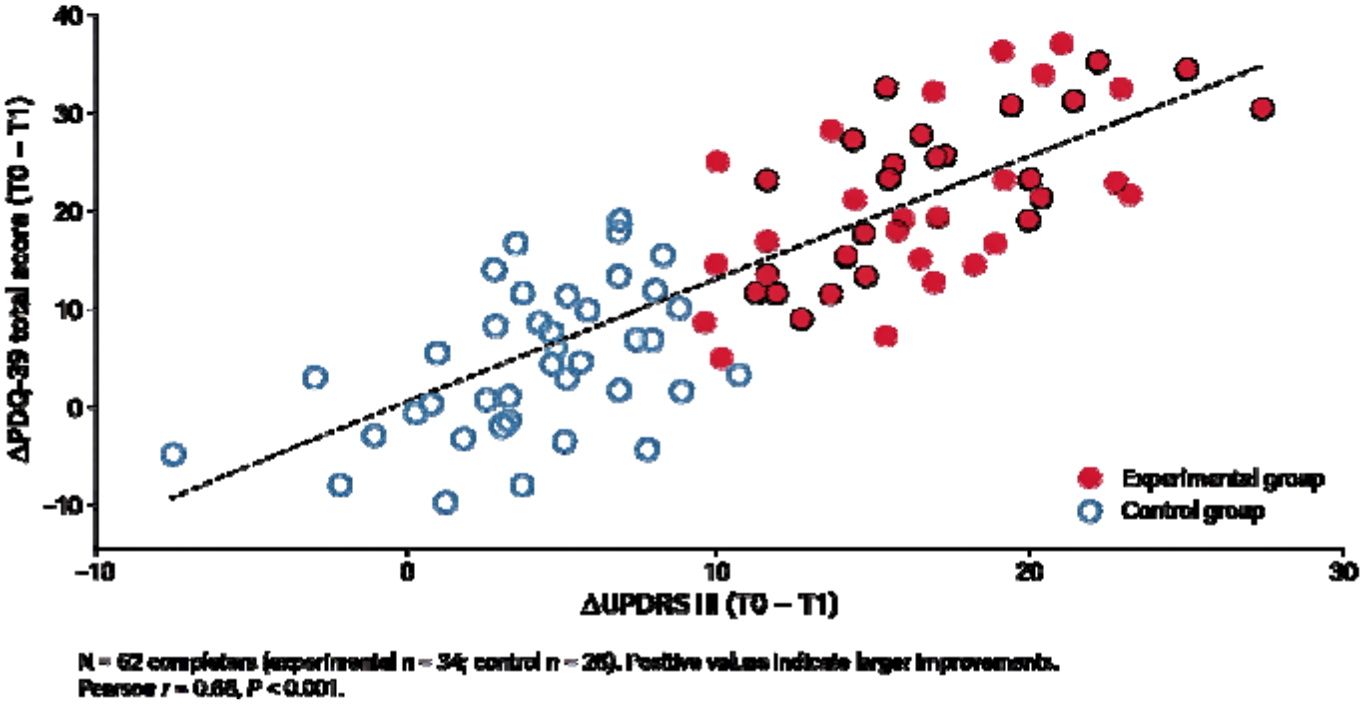
Correlation between motor and quality of life improvement. Scatter plot ofΔUPDRS III(T0− T1)againstΔPDQ 39 total score(T0−T1)for all completers(N=62).Filled symbols represent the experimental group and open symbols the control group.Pearson r=0.68, P<0.001.Positive values indicate larger improvements.

### 3.7 Exploratory decomposition and stratified observations

Because the experimental group received both more feedback and more therapist contact than the control group, we used the APP’s own training records and pre specified stratified variables to probe whether the effects were reducible to attention or novelty.Three observations are relevant.First, the median frequency of corrective prompts delivered by the APP fell by approximately 60%between week 2 and week 8, meaning that patients needed progressively less external cueing to hold target amplitude, the opposite of what passive dependence on apparatus would produce.Second, after daily online guidance was withdrawn at week 8, the experimental group did not regress but continued to improve at T2 on both UPDRS III and 10MWT;a benefit carried purely by therapist attention should have decayed at that point.Third, the exploratory strata pointed to plausible moderators rather than to a uniform effect:patients with disease duration below 5 years showed a trend toward larger improvement(meanΔUPDRS III 17.2±4.8 vs.14.5±5.1 points for longer durations, P=0.07);participants with regular caregiver assistance reached 100%session compliance versus 85.7%among those living alone(P=0.09);and Hoehn Yahr stage III participants maintained their gains at follow up without the continued improvement seen in earlier stages.None of these stratified comparisons was powered;they are reported to guide the design of confirmatory trials, not to establish moderation.

### 3.8 Post hoc power, sensitivity, and robustness

A post hoc power analysis for the primary comparison, based on the observed effect(d=1.28)and the achieved PP sample(n=34 vs.28), indicated statistical power of 99.9%atα=0.05, two tailed;the corresponding ITT power was 99.97%.The minimal detectable effect at 80%power was d=0.73 in the PP sample(equivalent to roughly 4 points on the UPDRS III at the pooled post intervention standard deviation of 5.59).The primary comparison was therefore more than adequately powered, and the observed effect far exceeded the detectable threshold;the same does not hold for the subgroup and moderation analyses in Section 3.7, which remain underpowered despite their large point differences, and for the smaller secondary outcomes, whose effects(d≈0.8)sit near the detectable boundary.

Sensitivity checks supported the robustness of the primary findings.PP and ITT analyses agreed in direction and significance for every outcome;with LOCF imputation the ITT estimates were conservative, since dropout participants who had not yet benefited at their last observation were carried forward with baseline values.No discontinuation was attributable to APP malfunction, and the reasons recorded for all withdrawals (physical tolerance, relocation, inability to persist, loss to follow up)were unrelated to technology operation, so an analysis excluding technically difficult APP use would coincide with the PP analysis.LOCF remains a coarse imputation strategy for longitudinal data, and mixed models for repeated measures or multiple imputation would be preferable in a fully powered trial;we did not prespecify them and report this openly as a limitation.Finally, the parametric bootstrap intervals for the three principal between group differences at T1(UPDRS III 4.17–9.98;10MWT 1.43–3.64;PDQ 39 6.67–14.85)corroborated the analytic confidence intervals in every case.

### 3.9 Safety

No serious adverse events occurred in either group.Two participants in the experimental group reported mild muscle soreness during the first training week, which resolved spontaneously without dose reduction or medication.No falls during unsupervised training were reported to the study team by either group.The intervention was thus well tolerated by an elderly sample training at home without direct supervision.

## 4. Discussion

This trial makes three contributions to the rehabilitation of Parkinson’s disease.A home based LSVT BIG program augmented by smartphone based real time motion feedback and brief daily online guidance produced large, sustained improvements in motor function and quality of life that exceeded conventional home exercise advice.The digitally supported approach achieved exceptional adherence(94.4%)and low dropout( 5.6%), attacking the long standing compliance problem of unsupervised home exercise.And the pattern of results, particularly the continued improvement after supervision was withdrawn, offers a coherent account of why the intervention worked:real time feedback appears to have closed the amplitude perception loop that PD breaks, allowing patients to execute high amplitude movements consistently and, over time, to internalize a more accurate sense of movement scale(Peterka et al., 2020).

### 4.1 Why did the experimental group outperform controls?

The core difficulty of unsupervised LSVT BIG is not forgetfulness or motivation.PD impairs the proprioceptive calibration needed to judge movement amplitude, so a patient who believes she is moving as big as in the clinic may in fact be moving at half that scale(Peterka et al., 2020).Without an external reference, the movements shrink.Our APP supplied that reference continuously and objectively, bypassing the impaired internal signal:when the algorithm detected amplitude decay it prompted immediately, forming the closed loop control system that home rehabilitation normally lacks.The sustained high movement quality compliance recorded by the APP, with an average of 87.5%of sessions meeting the amplitude target, indicates that automated cueing did substitute for the therapist’s supervisory function.

The most persuasive evidence for a learning effect, as opposed to a performance effect, comes from the follow up period.Feedback dependence, novelty, and therapist attention all predict decay once supervision stops;our experimental group instead continued to improve during the month in which daily guidance was withdrawn.We interpret this as tentative evidence that eight weeks of externally cued, high amplitude practice recalibrated the patient’s internal reference frame for movement amplitude, consistent with the physiological recalibration documented after supervised LSVT BIG(Peterka et al., 2020).We are careful with the claim. No neurophysiological measure was collected here, and the reanalysis of feedback frequency is observational;confirming the mechanism will require studies that measure sensorimotor cortical change directly.If confirmed, this closed loop formulation would extend existing neuroplasticity models of LSVT BIG by specifying how the intervention acts:not merely by strengthening motor output, but by re teaching the sensory reference frame against which movement is planned.

The Hawthorne critique deserves a direct answer rather than a footnote.The experimental group did receive more therapist contact, and participants who know they are being observed typically perform better, the classical Hawthorne pattern that complicates the interpretation of any participatory intervention.Three features of our data resist a purely non specific explanation, although none refutes it outright.The corrective prompt frequency declined by roughly 60%from week 2 to week 8, a within patient dose response trend that attention alone does not predict.Gains continued to accrue after the daily contact was withdrawn, when the novelty and the extra attention had both faded.And the effect sizes concentrated precisely in the amplitude dependent domains, mobility, daily activities, and bodily discomfort, rather than diffusing diffusely across mood and social domains.A definitive separation of specific from non specific effects requires an attention matched comparator, for instance daily phone calls of equal duration, which we recommend for the confirmatory trial.

### 4.2 Quality of life:from motor gains to lived experience

The PDQ 39 findings matter because they trace the pathway from motor change to lived experience.The largest domain effects, mobility, activities of daily living, and bodily discomfort, are exactly the domains most directly governed by movement amplitude and fluency.That emotional well being and stigma also improved more in the experimental group suggests a plausible psychosocial chain:a patient who can swing her arms while walking, rise from a chair without hesitation, and turn without shuffling may feel less marked by her disease, with consequences for mood and social engagement that generic exercise advice is less well positioned to produce.The strong correlation between motor and quality of life gains(r=0.68)reinforces the clinical coherence of this account, and the somewhat steeper slope in the experimental group hints, without proving, that the intervention format itself, daily human contact, gamified feedback, and home based delivery, added psychosocial value beyond the raw motor change.

### 4.3 Why did patients stick with it?

High adherence is the persistent failure point of home rehabilitation, and our control group’s one third non compliance and 22%dropout sit squarely within the published range(Goodwin et al., 2008;Yang et al., 2023).The experimental group’s 94%compliance and 5.6%dropout are far outside it.Four design features plausibly account for the difference.Real time feedback removed uncertainty:patients did not have to guess whether they were doing it right, and uncertainty is a major barrier for elderly patients acquiring new motor skil ls.Daily brief online guidance supplied accountability and social support, a therapist in the pocket.Home based delivery eliminated the transportation burden that falls hardest on patients with gait impairment.And the APP was engineered for its actual users, with large buttons, simple navigation, clear voice prompts, and an explicit family assistance mode;the 83.3/100 satisfaction score and the 97%willingness to continue suggest the engineering worked.Notably, the entire intervention required only a standard smartphone, no wearable sensors, no external cameras, no dedicated equipment, which is decisive for deployment in resource limited and rural settings where specialist rehabilitation is scarce(Espay et al., 2016).

### 4.4 Comparison with previous studies

Our results sit in a specific position within the LSVT BIG literature.Supervised, in hospital LSVT BIG reliably improves motor and quality of life outcomes(Fox et al., 2012;Millage et al., 2017;Ueno et al., 2017), and quantitative work confirms that the therapy changes both gait kinematics and movement amplitude perception(Matsuno et al., 2023;Peterka et al., 2020).Task oriented and modified BIG protocols extend these gains to hand function and balance(Choi et al., 2022;Eldemir et al., 2024).What has not worked, repeatedly, is the home setting:home based exercise programs in PD produce smaller and less durable effects than supervised training(Goodwin et al., 2008;Yang et al., 2023), and early smartphone app feasibility studies demonstrated engagement but did not target amplitude perception directly(Putzolu et al., 2023).Telerehabilitation trials of LSVT BIG narrowed the gap by having therapists supervise sessions synchronously by video(Aytutuldu et al., 2024), but this model is constrained by therapist availability and does not scale cheaply.Our design differs on the decisive variable:the feedback is automated, continuous, and available for every repetition of every session, with the therapist repositioned as a daily 15 minute coach rather than a per repetition supervisor.Compared with the large aerobics focused home trial of digitally supported exercise in PD, our program is shorter, amplitude specific, and built around a perceptual hypothesis, and it yielded effect sizes in the large range rather than the moderate range typical of generic home exercise(Ge et al., 2024).The sustained improvement during our follow up also contrasts with studies reporting decay of gains after supervised LSVT BIG ends, and we attribute that contrast, tentatively, to the prolonged exposure to closed loop amplitude feedback.Direct comparison across these studies is complicated by differences in follow up length and outcome instruments, and our single center sample imposes the usual caution.

### 4.5 Limitations

Several limitations bound what this trial can claim.First, it was a single center feasibility study with 72 participants in one Chinese tertiary hospital;multi center replication in more diverse health systems is required before any generalization.Second, follow up lasted 1 month;durability at 6 or 12 months is unknown. Third, the control group received less contact than the experimental group, and although the internal evidence reviewed above argues against a purely attentional explanation, an attention matched comparator remains the clean test.Fourth, the APP’s pose estimation algorithm was calibrated internally and has not been validated against laboratory grade motion capture;the feedback was sufficient to generate clinical gains, but its absolute accuracy is unestablished.Fifth, we collected no neurophysiological or biomarker measures, so the recalibration mechanism, however coherent, remains inferential.Sixth, secondary outcomes were analyzed without multiplicity adjustment by prespecified design, and the stratified analyses were unpowered;both sets of findings require confirmation.Seventh, LOCF imputation is a conservative and rather crude strategy, and mixed effects models should supersede it in the confirmatory trial.Eighth, the trial was registered close to the start of recruitment, and the sample size was anchored to a small internal pilot;both facts are disclosed here rather than smoothed over.Finally, the control intervention, biweekly telephone support, reflects routine practice in our health system but may understate what a best practice comparator could achieve.

### 4.6 Future directions

The findings define a clear research agenda.Multi center randomized trials with larger samples, 6 to 12 month follow up, and attention matched or active comparators should test efficacy and durability directly.Factorial designs that cross automated feedback with human guidance would isolate each component’s contribution.Neurophysiological studies using functional near infrared spectroscopy or electroencephalography during training could test the recalibration hypothesis against measured cortical change.Adaptive feedback algorithms that taper cueing as performance stabilizes would address the one participant in our cohort who experienced continuous prompting as intrusive, and integration with wearable sensors would extend amplitude monitoring beyond training sessions into daily life.Implementation research in rural and low resource settings, where the smartphone only design is most valuable, should follow.

### 4.7 Clinical implications

For clinicians, the study offers a protocol implementable with a smartphone alone, no specialized equipment, for patients who cannot easily reach in hospital therapy.For patients, it converts home exercise from passive advice into monitored, corrective, and progressively self sustaining practice.For health systems facing a shortage of rehabilitation therapists, the low cost design suggests a scalable adjunct, not a replacement, for professional care.All of these implications are provisional until confirmed in larger multi center trials, and the present evidence supports feasibility and signals efficacy;it does not license routine clinical adoption on its own.

## 5. Conclusions

This randomized controlled feasibility trial showed that home based LSVT BIG training augmented by smartphone based real time amplitude feedback and daily online therapist guidance is feasible, safe, and, relative to conventional home exercise, associated with large improvements in motor function(UPDRS III, d=1.28;10MWT, d=1.05)and quality of life(PDQ 39, d=1.08)in patients with idiopathic PD at Hoehn Yahr stages I–III.Compliance reached 94.4%, dropout fell to 5.6%, and user satisfaction was high.The continued improvement after intensive supervision was withdrawn, together with the declining need for corrective prompts, supports the hypothesis that closed loop amplitude feedback fosters genuine recalibration of movement perception rather than transient performance gains, although direct neurophysiological confirmation is still lacking.Boundaries are equally clear:single center, modest sample, short follow up, unpowered secondary and subgroup analyses, and no attention matched comparator.We therefore position this study as hypothesis generating and call for multi center, adequately powered confirmatory trials.Within those limits, a smartphone, a structured high amplitude protocol, and a daily quarter hour of therapist time may extend evidence based PD rehabilitation into the place where patients actually live.

## Declarations

### Author Contributions

Conceptualization, D.X.and X.L.;methodology, J.X.and Y.L.;software, Q.L.;validation, X.S., C.X.and Z.L.;formal analysis, X.L.and D.X.;investigation, X.L., J.X.and Y.L.;resources, D.X.;data curation, X.L.and Q.L.;writing, original draft preparation, X.L.;writing, review and editing, D.X., J.X.and Z.L.; visualization, X.S.;supervision, D.X.;project administration, D.X.All authors have read and agreed to the published version of the manuscript.

### Institutional Review Board Statement

The study was approved by the Medical Ethics Committee of the Lianyungang Affiliated Hospital of Nanjing University of Chinese Medicine(Approval No.2023 Ethical Review(XJS) 28, December 31, 2023)and conducted according to the Declaration of Helsinki.

### Informed Consent Statement

Written informed consent was obtained from all participants before enrollment.

### Data Availability Statement

The anonymized data supporting the reported results are available from the corresponding author, Dong Xu, upon reasonable request.

## Data Availability

https://www.medicalresearch.org.cn/clinicalResearch/researchMain
https://www.chictr.org.cn/bin/userProject

https://www.chictr.org.cn/bin/userProject

## Acknowledgments

The authors thank all patients and their families for their participation, and the rehabilitation team of the Lianyungang Affiliated Hospital of Nanjing University of Chinese Medicine for technical assistance.No generative artificial intelligence tools were used in the analysis or interpretation of the trial data.

## Tables Notes

All tables report data as mean±SD for continuous measures and n(%)for categorical measures.Within group significance marks refer to Bonferroni corrected post hoc comparisons following repeated measures analysis of variance:\*P<0.05 vs.T0 within the same group;†P<0.05 vs.T1 within the experimental group.Between group tests were two tailed atα=0.05.Primary outcome tables present the per protocol(PP)analysis;every table also notes the intention to treat(ITT, N=72, LOCF)confirmation of between group differences.Secondary outcome P values are exploratory and unadjusted for multiplicity, as prespecified.

## Supplementary Materials

The following are available online.Table S1, completed CONSORT 2025 checklist mapped to manuscript page numbers.Figure S1, standardized CONSORT participant flow diagram.Figure S2, graphical abstract summarizing the trial design, intervention components, and principal findings.Supplementary Code S1, full statistical analysis plan and output syntax, including baseline comparisons, repeated measures analysis of variance, simple effects and Bonferroni corrected post hoc tests, effect size and confidence interval computations, the parametric bootstrap routine with fixed seed, the post hoc power analysis, and the correlation analysis.

---

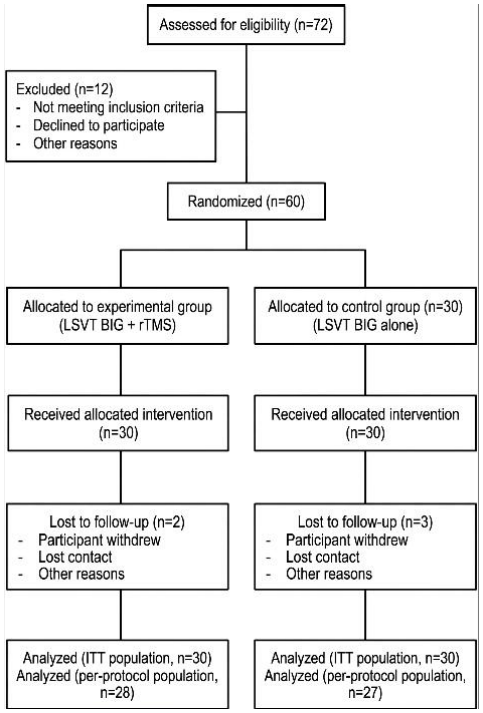

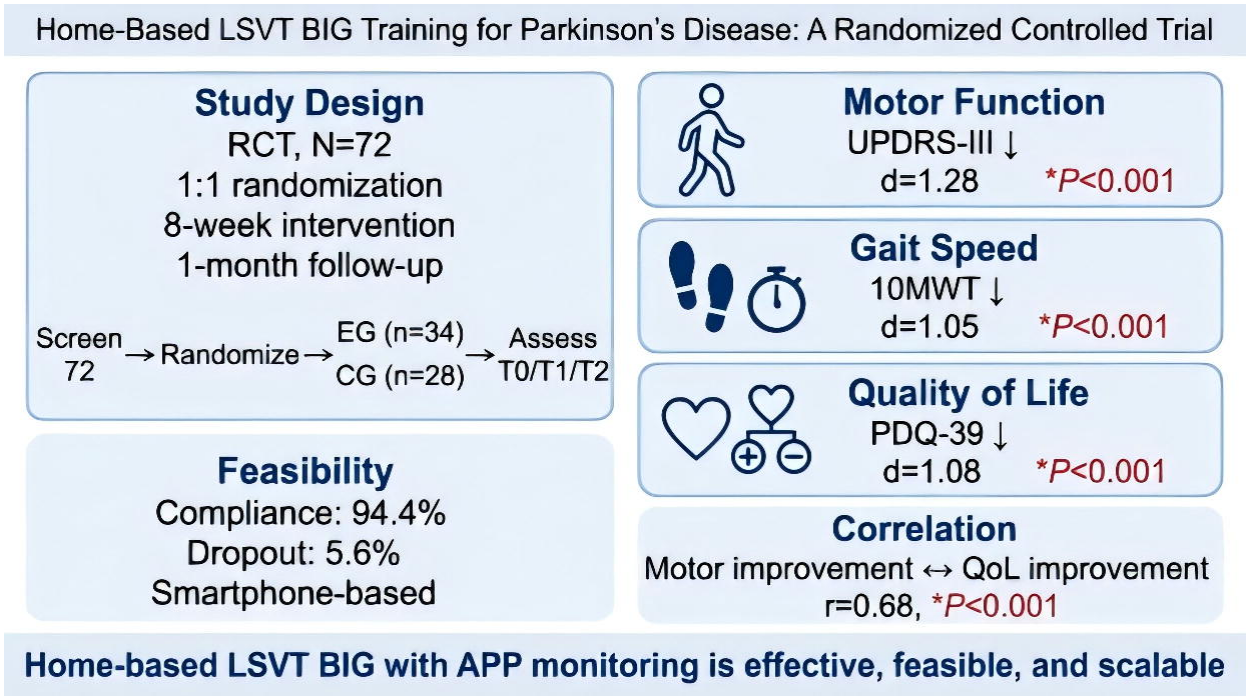

